# Inversion of the therapeutic ladder in *Escherichia coli*: falling extended-spectrum cephalosporin non-susceptibility with rising carbapenem non-susceptibility and difficult-to-treat resistance across 13 years at a Saudi tertiary hospital

**DOI:** 10.64898/2026.12.23.26371380

**Authors:** Abdulah J. Alqahtani, Yahya Shabi, Ali Somily, Khalifa Binkhamis, Nada Abdullah Alharbi, Thamir Saad Alsaeed, Esmahan Tahtouh, Norah yahya Algathradi Asiri, Abdulrahman ALObaidi, Wejdan Abdurahman Al-Beshri, Nada Mohammed Al-Sharman, Waad Saeed Al-qahtani, Dina Ahmed AL-Jaber, Albandari Bandar Al-Qahtani, Ibrahim Tawhari

## Abstract

**Introduction:** Aggregate multidrug-resistance metrics summarize local resistance but weight every antimicrobial category equally and can move in the opposite direction to resistance among last-line agents. We examined whether the resistance burden in *Escherichia coli* shifted between antimicrobial classes over 13 years at a Saudi tertiary hospital.

**Methods:** We retrospectively analyzed 8,437 deduplicated *E. coli* isolate-episodes from 5,794 patients at Aseer Central Hospital between 12 August 2012 and 15 August 2024. Three co-primary phenotypes were analyzed: extended-spectrum cephalosporin non-susceptibility (ESC-NS), carbapenem non-susceptibility, and difficult-to-treat resistance (DTR), each operationalized from published case definitions. Annual proportions carried Wilson score 95% confidence intervals (CI). Trends were estimated by segmented binomial regression with up to two joinpoints, patient-clustered robust standard errors and delta-method average annual percentage change (AAPC). Adjusted estimates came from segmented modified-Poisson models. All values were derived independently three times and reconciled. Analyses were complete-case; evaluability was 76.9% for ESC-NS, 99.3% for carbapenems and 74.8% for DTR.

**Results:** ESC-NS fell from 64.1% in 2012 to 2014 to 37.1% in 2022 to 2024 (AAPC −4.95%; 95% CI −5.84 to −4.05; adjusted risk ratio [aRR] 0.66; 0.60 to 0.72). Over the same interval carbapenem non-susceptibility rose from 5.4% to 11.5% (AAPC +7.21%; +4.21 to +10.31; aRR 2.24; 1.70 to 2.94) and DTR rose from 1.1% to 2.1% (AAPC +15.57%; +6.84 to +25.02; aRR 2.00; 1.05 to 3.78). In post hoc analyses restricted to 2018 to 2024, when carbapenem testing was near-universal, carbapenem non-susceptibility rose by +17.8% per year (+12.4 to +23.5), reproduced at +19.7% per year in a fixed-panel cohort and, for meropenem alone across 2017 to 2024, +15.0% per year. Multidrug resistance fell over the same period (AAPC −2.70%; −3.33 to −2.07), while non-susceptibility rose for every carbapenem but fell for the cephalosporins, aminoglycosides and fluoroquinolones.

**Conclusion:** Resistance in *E. coli* did not simply decline. It moved up the therapeutic ladder. The class clinicians escalate to deteriorate while the class they escalate from improved, a divergence that a falling aggregate multidrug-resistance figure conceals. Local antibiograms and stewardship dashboards that report multidrug resistance alone will misrepresent the direction of travel.

## Introduction

*Escherichia coli* is the most frequently isolated gram-negative pathogen in hospital laboratories, the leading cause of urinary tract infection, the most common cause of bloodstream infection in long-running surveillance series [1–2]. Its resistance profile therefore sets the practical ceiling on how conservatively a hospital can prescribe. It is also the single largest contributor to the global burden of bacterial antimicrobial resistance: of an estimated 4.95 million deaths associated with resistance in 2019, more were linked to *E. coli* than to any other pathogen, with resistance to third-generation cephalosporins and fluoroquinolones among the leading pathogen-drug combinations [3], and current projections expect the burden to keep rising to 2050, fastest for carbapenem resistance in gram-negative organisms [4]. Over the past two decades the dominant concern has been the spread of extended-spectrum beta-lactamases, which removed third-generation cephalosporins from reliable empiric use in many settings and shifted prescribing toward carbapenems. The World Health Organization lists carbapenem-resistant and third-generation cephalosporin-resistant Enterobacterales among its critical-priority pathogens precisely because that shift leaves little behind it [5].

These pressures are acute in Saudi Arabia and the wider Gulf. CTX-M-type extended-spectrum beta-lactamases are entrenched in the region’s Enterobacterales [6], contemporary Saudi collections have reported extended-spectrum beta-lactamase activity in roughly a quarter of Enterobacterales alongside high multidrug resistance [7], *E. coli* is the most frequently recovered organism in multi-hospital national surveillance [8], and carbapenemase-producing *E. coli* and *K. pneumoniae*, dominated by OXA-48 and NDM enzymes, are documented across Gulf Cooperation Council states [9–11]. At this tertiary center, companion studies from the same surveillance program have described escalating carbapenem and difficult-to-treat resistance in *Klebsiella* species [12], rising carbapenem resistance in *Morganellaceae* [13], a decade of *Pseudomonas aeruginosa* resistance trends [14], rising MRSA [15], nosocomial *Enterococcus* infections[16], gram-positive uropathogens [17], sterile body fluid infections [18], skin and soft tissue infections [19] and bloodstream infections in hemodialysis patients [20]. The organism this program isolates most often, *E. coli*, has until now lacked a dedicated long-series analysis.

Surveillance reports usually summarize this landscape with an aggregate metric, most often multidrug resistance as defined by Magiorakos et al. 2012 [21]. That metric counts antimicrobial categories without weighting them, so an isolate non-susceptible to ampicillin, trimethoprim-sulfamethoxazole and tetracycline is counted identically to one non-susceptible to a carbapenem, an extended-spectrum cephalosporin and a fluoroquinolone. The two isolates present entirely different clinical problems, and applying different aggregate definitions to identical isolate collections changes measured multidrug-resistance rates several-fold [22]. A hospital whose resistance burden migrates from common oral agents toward last-line agents can therefore show a falling multidrug-resistance rate while its therapeutic options narrow. Difficult-to-treat resistance was proposed to re-anchor classification to therapeutic consequence, defining isolates non-susceptible to all first-line beta-lactams and fluoroquinolones, and predicts mortality beyond older categories [23]; where it is tracked longitudinally it has been rising [24].

Whether that migration is occurring, and whether an aggregate metric would detect it, is an empirical question that requires a long series, stable denominators and phenotype definitions anchored to published criteria [21, 23]. Single-center antibiogram reports rarely provide all three, and reports that do rarely audit the possibility that a trend is an artifact of a changing test panel rather than a change in biology.

We analyzed 13 years of *E. coli* isolates from a tertiary hospital in southern Saudi Arabia to test whether the resistance burden moved between antimicrobial classes rather than simply rising or falling. This analysis adds five elements not usually present in single-center surveillance: a carbapenem outcome with 99.3% denominator completeness; a prespecified fixed-panel cohort that converts the study’s principal threat to validity into a reported result; decomposition of every composite phenotype into its constituent agents; patient-clustered inference with bootstrap joinpoint location intervals; and absolute-risk framing of the change, which is the quantity that changes empiric prescribing.

## Materials and methods

### Study design, setting and participants

We conducted a retrospective surveillance analysis at Aseer Central Hospital, a 500-bed tertiary-care facility serving the Aseer region of southern Saudi Arabia. The study followed STROBE guidance for observational studies and was designed as a culture-based surveillance analysis rather than a clinically adjudicated infection cohort [27]. The source population comprised patients aged 12 years or older with any clinical culture yielding *Escherichia coli* between 12 August 2012 and 15 August 2024.

Patients younger than 12 years were excluded because pediatric services were transferred from Aseer Central Hospital to a dedicated pediatric hospital early in the study period; retaining these records would have introduced a structural artifact into temporal trend analyses. Records with an invalid or missing medical record number, isolates recorded under a pediatric service line, a single neonatal isolate, records with a recorded age of 110 years or above, and exact duplicate records were also excluded. The exclusion sequence and its counts are shown in Fig. 1.

**Fig. 1.**
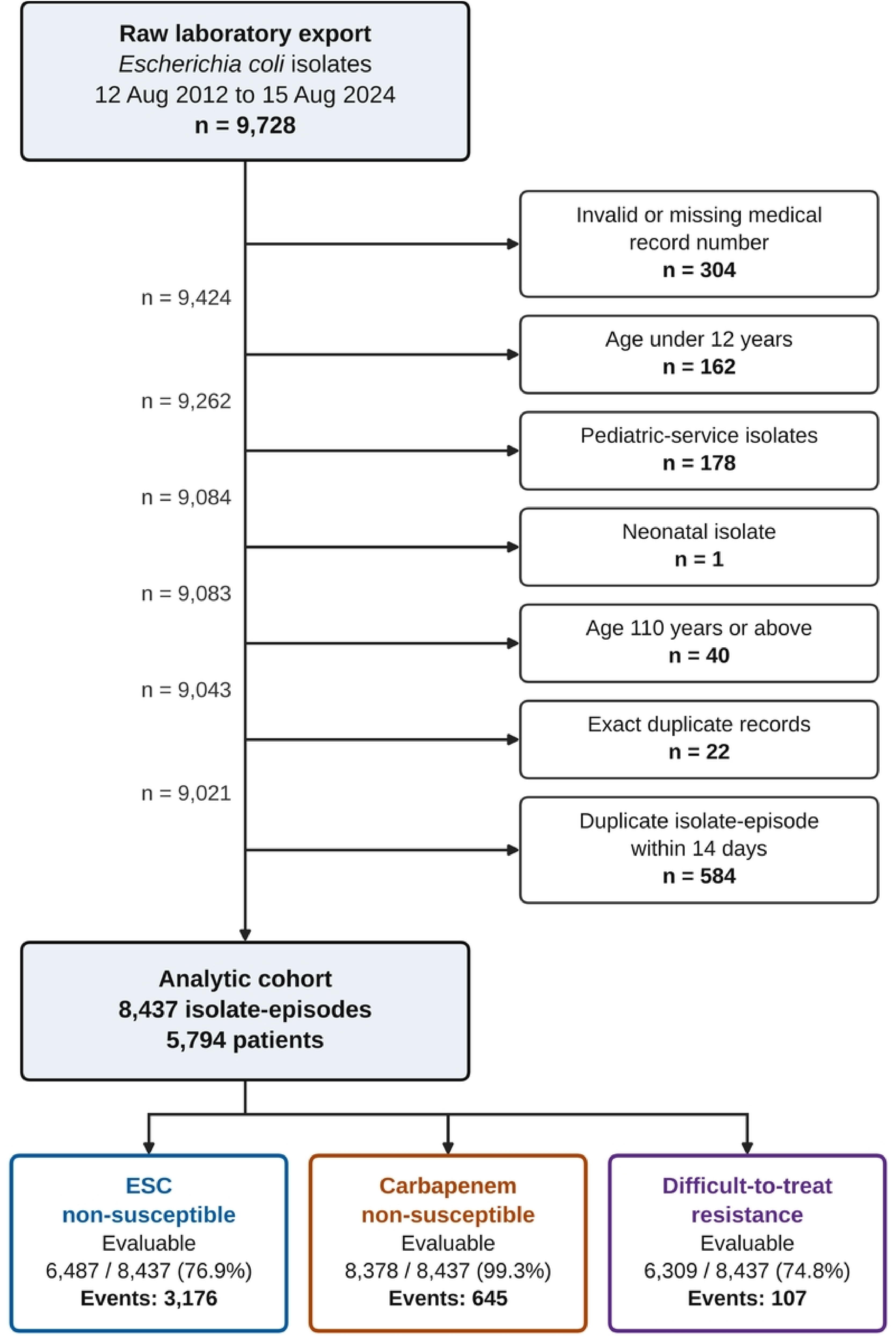
Study flow and phenotype evaluability. Each exclusion from the raw laboratory export is shown in its own box with its count, and the running cohort size is shown on the connecting spine, from 9,728 records to the analytic cohort of 8,437 deduplicated isolate-episodes from 5,794 patients; the lower boxes give the number of isolate-episodes evaluable for each of the three co-primary phenotypes and the number of events within each. ESC, extended-spectrum cephalosporin.

### Deduplication and unit of analysis

For isolate-level trend analyses, same-species isolates from the same patient within a 14-day window were considered duplicate isolate-episodes and only the first was retained. This study has no clinical outcome layer, so the isolate-episode is the sole unit of analysis. After deduplication the analytic cohort comprised 8,437 isolate-episodes from 5,794 patients. Because patients could still contribute more than one episode across the series, all inferential models carry patient-clustered robust standard errors.

### Identification and susceptibility testing

Identification and antimicrobial susceptibility testing (AST) was performed with the VITEK 2 system (bioMérieux, Marcy-l’Étoile, France) using gram-negative identification and AST cards. MALDI-TOF MS was not available during the study period. Minimum inhibitory concentrations were interpreted using the Clinical and Laboratory Standards Institute (CLSI) breakpoints in use at the time of testing; raw MIC values were not available for retrospective reinterpretation under a single breakpoint standard [26]. Intermediate and resistant results were analyzed as non-susceptible, a grouping made necessary by breakpoint revisions across the 13-year period and by the structure of the laboratory export, in which the original four-level code was collapsed before extraction.

### Laboratory quality assurance and quality control

Identification and antimicrobial susceptibility testing were performed using the VITEK 2 system according to the manufacturer’s instructions and CLSI M100 recommendations. Internal quality control was performed according to the microbiology laboratory standard operating procedures using reference strains including *Escherichia coli* ATCC 25922, *Pseudomonas aeruginosa* ATCC 27853, and *Klebsiella pneumoniae* ATCC 700603. QC results were accepted only when results fell within the manufacturer- and CLSI-specified ranges. Failed QC results triggered repeat testing and review of inoculum preparation, card lot, instrument status, and maintenance records before patient results were released.

Neither phenotypic carbapenemase confirmation (for example the modified carbapenem inactivation method or the Carba NP test) nor molecular carbapenemase detection was performed. Carbapenem non-susceptibility and difficult-to-treat resistance were classified solely from VITEK 2 antimicrobial susceptibility results, interpreted using the CLSI breakpoints in use at the time of testing and the reference phenotype definitions applied in this study [23].

### Resistance phenotype definitions

Interpretive criteria were read from CLSI M100, 36th edition, 2026 [26], and no EUCAST criteria were used at any point. *Extended-spectrum cephalosporin non-susceptibility (ESC-NS)* was defined as non-susceptibility to at least one of cefotaxime, ceftriaxone, ceftazidime or cefepime, following the agent list used by Kadri et al., 2018 [23], Table 1. An isolate was evaluable when at least one of those four agents was tested; 6,487 of 8,437 isolate-episodes (76.9%) were evaluable. This column is a phenotypic surrogate and is deliberately not labeled as ESBL production, because a non-susceptible third-generation cephalosporin result does not distinguish extended-spectrum beta-lactamase from plasmid-mediated or derepressed AmpC production, nor from porin loss.

**Table 1.**
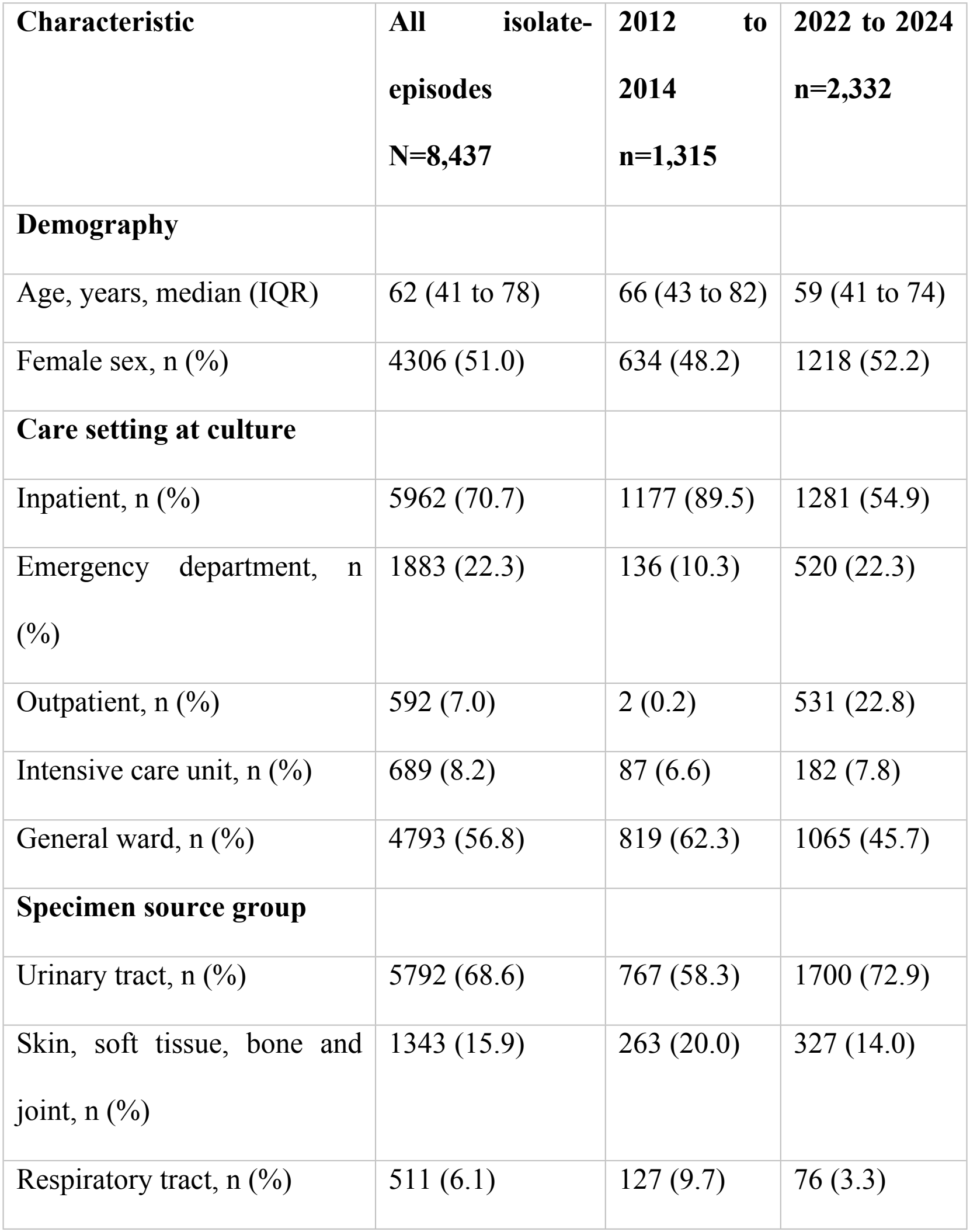
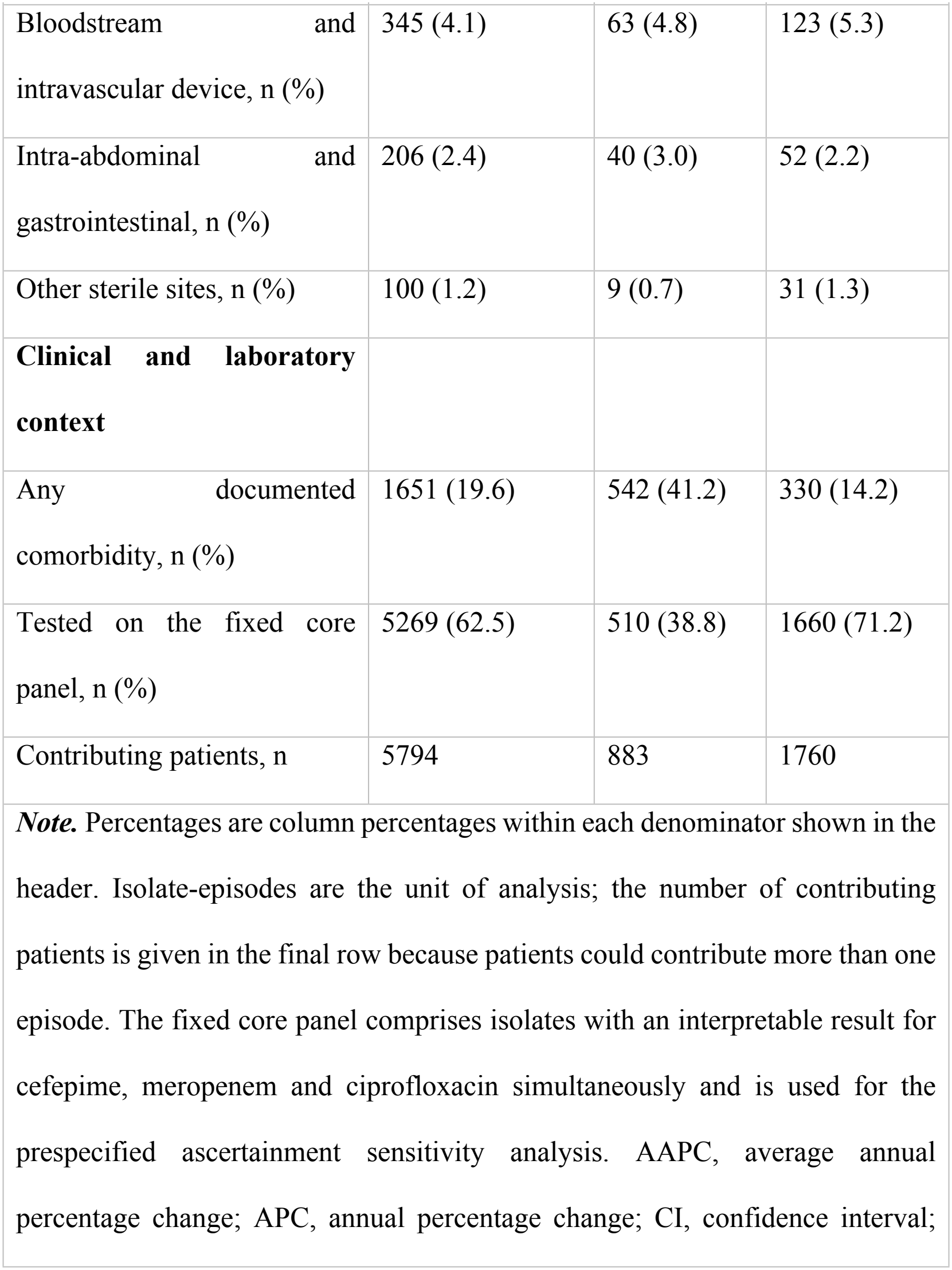
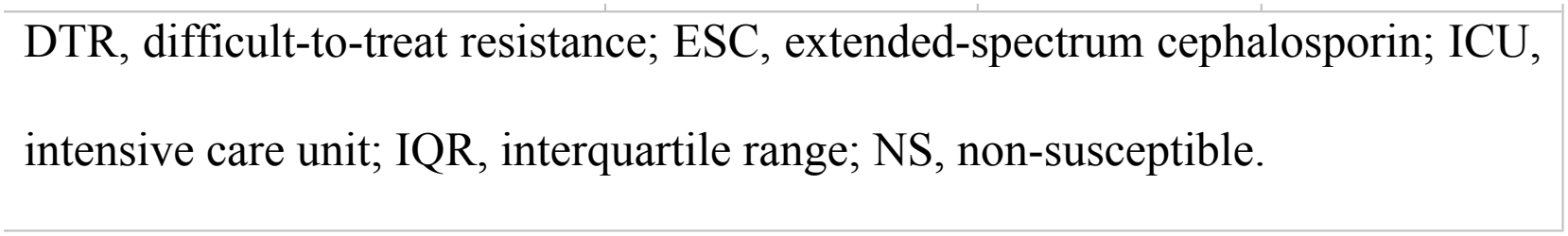
Characteristics of 8,437 deduplicated *Escherichia coli* isolate-episodes, overall and in the first and last three-year windows of the study period, Aseer Central Hospital, 2012 to 2024.

*Carbapenem non-susceptibility* was defined as non-susceptibility to at least one of ertapenem, imipenem or meropenem. An isolate was evaluable when at least one carbapenem was tested; 8,378 of 8,437 isolate-episodes (99.3%) were evaluable, the most complete denominator of any phenotype in the dataset.

*Difficult-to-treat resistance (DTR)* was adapted from Kadri et al., 2018 [23] and defined as non-susceptibility to all tested carbapenems, all tested extended-spectrum cephalosporins and all tested fluoroquinolones, with piperacillin-tazobactam and aztreonam contributing when tested. The evaluability gate was applied first: DTR was assigned only when at least one carbapenem, at least one extended-spectrum cephalosporin and at least one fluoroquinolone had been tested. On that gate, 6,309 of 8,437 isolate-episodes (74.8%) were evaluable.

*Multidrug resistance (MDR)* was defined per Magiorakos et al., 2012 [21] as non-susceptibility to at least one agent in at least three antimicrobial categories, and is reported as a secondary contextual outcome only. Colistin and tigecycline categories were removed before counting because CLSI M100, 36th edition, publishes no susceptible category for colistin against Enterobacterales and no tigecycline breakpoint for this organism, so retaining them would have made every result non-susceptible by construction. An isolate required at least 8 of the 15 remaining categories to be evaluable before an MDR status was assigned, so that sparse testing was never silently read as susceptibility; 5,350 of 8,437 (63.4%) met that threshold. Extensively drug-resistant and pandrug-resistant categories were declared non-assessable, because ceftaroline was never tested and chloramphenicol was tested in 31 isolates (0.4%), and Magiorakos Table 3 permits removal of a category only for intrinsic resistance, not for absence of testing. *E. coli* has no intrinsic resistance to any category in Magiorakos Table 3, and CLSI M100, 36th edition, Appendix B records no intrinsic beta-lactam resistance in this species, so no category was removed on intrinsic-resistance grounds.

All three co-primary phenotypes are non-susceptibility analogues of the published definitions rather than the definitions themselves, because the source export merges intermediate with resistant. Relative to a strict resistance-based criterion they will over-call, in one direction only, by the number of intermediate results. Definitions are reported with the suffix “non-susceptible” throughout for that reason.

### Complete-case analysis and antimicrobial agent reporting

Analyses were conducted using complete case data; susceptibility data were not imputed. Isolates lacking an interpretable result for a given agent or category were excluded from the denominator for that agent or category rather than assumed susceptible. Antimicrobial agents are reported according to CLSI M100-Ed36 Table 1A-1: cumulative non-susceptibility is summarized as n/N (%) for every agent reportable for *E. coli* (eTable 1), with intermediate results merged with resistant into the non-susceptible category. Nitrofurantoin and fosfomycin, whose breakpoints apply to urinary isolates only, are reported exclusively for urinary-source isolate-episodes throughout [26]; percentages are suppressed where fewer than 30 isolates were tested [27]. Testing coverage for the principal first-line agents ranged from approximately 61% to 97% (ciprofloxacin 96.8%, trimethoprim-sulfamethoxazole 97.5%, amikacin 97.0%, gentamicin 95.7%, piperacillin-tazobactam 93.3%, imipenem 93.6%, meropenem 88.0%, cefepime 71.7%, ceftazidime 69.7%, ertapenem 60.7%) and was lower for less routinely tested agents such as cefotaxime (29.7%) and ceftriaxone (15.8%); tested denominators for every reportable agent are carried in eTable 1.

### Statistical analysis

Categorical variables are reported as frequencies and percentages and continuous variables as medians with interquartile ranges. Annual proportions carry Wilson score 95% confidence intervals.

Temporal trends were estimated by segmented (joinpoint) binomial regression with a log link, allowing up to two joinpoints, with the grid search constrained to joinpoint positions at least 2 years from either study boundary and at least 2 years apart. The number of joinpoints was selected by Bayesian information criterion computed on the 13 annual binomial observations, following the National Cancer Institute Joinpoint convention [29–30]. Point estimates come from the year-aggregated fit; standard errors come from an individual-level refit of the identical design matrix with patient-clustered robust covariance. The annual percentage change (APC) within a segment and the average annual percentage change (AAPC) across the period were derived with delta-method confidence intervals [30]. Adjusted trends were estimated by segmented modified-Poisson regression with robust variance [31], holding the selected joinpoints fixed and adjusting for age 65 years or older, male sex, ICU care level at culture, urinary specimen source and inpatient setting.

The prespecified era contrast compared the first and last three-year windows of the series, 2012 to 2014 against 2022 to 2024, as crude and adjusted risk ratios and as an absolute risk difference in percentage points with Newcombe hybrid score intervals. A false discovery rate of 5% was controlled across the three co-primary AAPC tests by the Benjamini-Hochberg procedure. Uncertainty in joinpoint location was assessed by a nonparametric bootstrap resampling patients rather than isolates, with 2,000 resamples. Stability was assessed by refitting the whole pipeline 13 times, each omitting one calendar year.

Because antimicrobial test panels changed materially over 13 years, every trend was repeated in a prespecified fixed core-panel cohort, comprising the 5,269 isolate-episodes with an interpretable result for cefepime, meropenem and ciprofloxacin simultaneously, and separately for each individual agent contributing to a composite phenotype. Stratified trends were analyzed only where a stratum contained at least 50 events, at least 100 evaluable isolates and a prevalence between 0.5% and 99.5%, thresholds chosen so that a segmented model with 2 to 4 parameters retains at least 12.5 events per parameter [32–33].

Analyses used Python 3.10.12, NumPy 2.2.6, pandas 2.3.3, Matplotlib 3.10.9, openpyxl 3.1.5, SQLite 3 (Python standard library). No commercial statistical package was used. All statistical routines used in this study, including the segmented binomial fit, the cluster-robust sandwich, the delta-method AAPC variance, the Wilson and Newcombe intervals and the Benjamini-Hochberg procedure, were implemented directly rather than called from a library, which is what made three independent derivations possible. The procedure and its result are described in eMethods. Model equations, the joinpoint grid search and selection rule, the covariable specification, the feasibility assessment and all supplementary analyses are provided in the eMethods and Supplementary Material (eTables 1 to 7, eFig. 1 to 7).

### Method limitations declared in advance

Four limitations are properties of the method rather than of the interpretation and are stated here. First, intermediate results are merged with resistant, so all phenotypes over-call relative to strict resistance-based criteria. Second, no carbapenemase confirmation was performed, so carbapenem non-susceptibility cannot be attributed to a carbapenemase rather than to AmpC or extended-spectrum beta-lactamase production combined with porin loss. Third, raw MICs could not be retrieved, so results could not be reinterpreted under a single breakpoint edition. Fourth, antimicrobial consumption data were not available, so no trend reported here can be linked to prescribing volume.

### Ethics

The study was conducted in accordance with the principles of the Declaration of Helsinki. It was approved by the Institutional Review Board of the Aseer Health Cluster (IRB #F7-2-2025; Full Board approval granted 16 April 2025; IRB registration H-06-B-091); consent was waived for retrospective de-identified data. The data were accessed for research purposes between 17 April 2025 and 17 July 2025. During data extraction and deduplication, the authors had access to patients’ medical record numbers, which were replaced with study codes before analysis; the authors had no access to patient names or national identification numbers, or to any information that could identify individual participants after data collection.

## Results

### Cohort

The analytic cohort comprised 8,437 *E. coli* isolate-episodes from 5,794 patients cultured between 12 August 2012 and 15 August 2024 (Fig. 1). Median age was 62 years (IQR 41 to 78) and 4,306 isolates (51.0%) came from female patients. Most isolates were from inpatients (5,962; 70.7%), with 1,883 (22.3%) from the emergency department and 592 (7.0%) from outpatients; 689 (8.2%) came from patients in intensive care. The urinary tract was the commonest source group (5,792; 68.6%), followed by skin, soft tissue, bone and joint (1,343; 15.9%), respiratory tract (511; 6.1%) and bloodstream or intravascular device (345; 4.1%).

Case mix shifted substantially across the series (Table 1). Between 2012 to 2014 and 2022 to 2024 the inpatient share fell from 89.5% to 54.9% while the outpatient share rose from 0.2% to 22.8%, median age fell from 66 to 59 years, and the proportion with any documented comorbidity fell from 41.2% to 14.2%. This shift is the reason adjusted estimates are reported alongside crude ones throughout.

Evaluability differed by phenotype and is reported with every estimate. Carbapenem non-susceptibility was evaluable in 8,378 of 8,437 isolate-episodes (99.3%), ESC-NS in 6,487 (76.9%) and DTR in 6,309 (74.8%) (Fig. 1). Across the whole series, 3,176 of 6,487 evaluable isolates were ESC-NS (49.0%; 95% CI 47.7 to 50.2), 645 of 8,378 were carbapenem non-susceptible (7.7%; 95% CI 7.1 to 8.3) and 107 of 6,309 met DTR criteria (1.7%; 95% CI 1.4 to 2.0). Annual counts, denominators and Wilson intervals for all three phenotypes are given in Table 2.

**Table 2.** Annual prevalence of the three co-primary resistance phenotypes among evaluable *Escherichia coli* isolate-episodes, 2012 to 2024.

| **Year** | **ESC non-susceptible n/N, % (95% CI)** | **Carbapenem non-susceptible n/N, % (95% CI)** | **DTR n/N, % (95% CI)** |
|---|---|---|---|
| 2012 | 111/164, 67.7 (60.2 to 74.4) | 8/171, 4.7 (2.4 to 9.0) | 1/157, 0.6 (0.1 to 3.5) |
| 2013 | 358/584, 61.3 (57.3 to 65.2) | 38/591, 6.4 (4.7 to 8.7) | 4/538, 0.7 (0.3 to 1.9) |
| 2014 | 337/509, 66.2 (62.0 to 70.2) | 23/520, 4.4 (3.0 to 6.5) | 8/474, 1.7 (0.9 to 3.3) |
| 2015 | 329/501, 65.7 (61.4 to 69.7) | 20/495, 4.0 (2.6 to 6.2) | 7/484, 1.4 (0.7 to 3.0) |
| 2016 | 416/629, 66.1 (62.4 to 69.7) | 22/628, 3.5 (2.3 to 5.2) | 10/616, 1.6 (0.9 to 3.0) |
| 2017 | 182/370, 49.2 (44.1 to 54.3) | 48/535, 9.0 (6.8 to 11.7) | 15/369, 4.1 (2.5 to 6.6) |
| 2018 | 149/382, 39.0 (34.2 to 44.0) | 27/694, 3.9 (2.7 to 5.6) | 2/382, 0.5 (0.1 to 1.9) |
| 2019 | 285/622, 45.8 (41.9 to 49.7) | 46/868, 5.3 (4.0 to 7.0) | 13/621, 2.1 (1.2 to 3.5) |
| 2020 | 131/362, 36.2 (31.4 to 41.3) | 48/623, 7.7 (5.9 to 10.1) | 3/361, 0.8 (0.3 to 2.4) |
| 2021 | 228/613, 37.2 (33.5 to 41.1) | 99/930, 10.6 (8.8 to 12.8) | 8/610, 1.3 (0.7 to 2.6) |
| 2022 | 274/636, 43.1 (39.3 to 47.0) | 84/772, 10.9 (8.9 to 13.3) | 8/605, 1.3 (0.7 to 2.6) |
| 2023 | 300/781, 38.4 (35.1 to 41.9) | 116/970, 12.0 (10.1 to 14.2) | 14/759, 1.8 (1.1 to 3.1) |
| 2024 | 76/334, 22.8 (18.6 to 27.5) | 66/581, 11.4 (9.0 to 14.2) | 14/333, 4.2 (2.5 to 6.9) |
| All years | 3176/6487, 49.0 (47.7 to 50.2) | 645/8378, 7.7 (7.1 to 8.3) | 107/6309, 1.7 (1.4 to 2.0) |

***Note.*** Cells give events over evaluable isolate-episodes, then the percentage with a Wilson score 95% confidence interval. Denominators differ between phenotypes and between years because an isolate is evaluable for a phenotype only when the agents required by its definition were tested; susceptibility results were never imputed. 2012 begins on 12 August and 2024 ends on 15 August, so both are partial calendar years. AAPC, average annual percentage change; APC, annual percentage change; CI, confidence interval; DTR, difficult-to-treat resistance; ESC, extended-spectrum cephalosporin; ICU, intensive care unit; IQR, interquartile range; NS, non-susceptible.

### Extended-spectrum cephalosporin non-susceptibility declined

ESC-NS fell across the period, from 67.7% (111 of 164; 95% CI 60.2 to 74.4) in 2012 to 22.8% (76 of 334; 95% CI 18.6 to 27.5) in 2024 (Table 2, Fig. 2). Segmented regression selected joinpoints at 2016 and 2018, describing a flat early phase (APC +0.86% per year from 2012 to 2016), an abrupt fall (APC −19.09% per year from 2016 to 2018) and a slower continuing decline thereafter (APC −3.59% per year from 2018 to 2024). The average annual percentage change was −4.95% (95% CI −5.84 to −4.05; *P* < .001 after false discovery rate control) and remained negative after adjustment for age, sex, ICU status, urinary source and inpatient setting (−3.70%; 95% CI −4.61 to −2.78; *P* < .001) (Table 3).

**Fig. 2.**
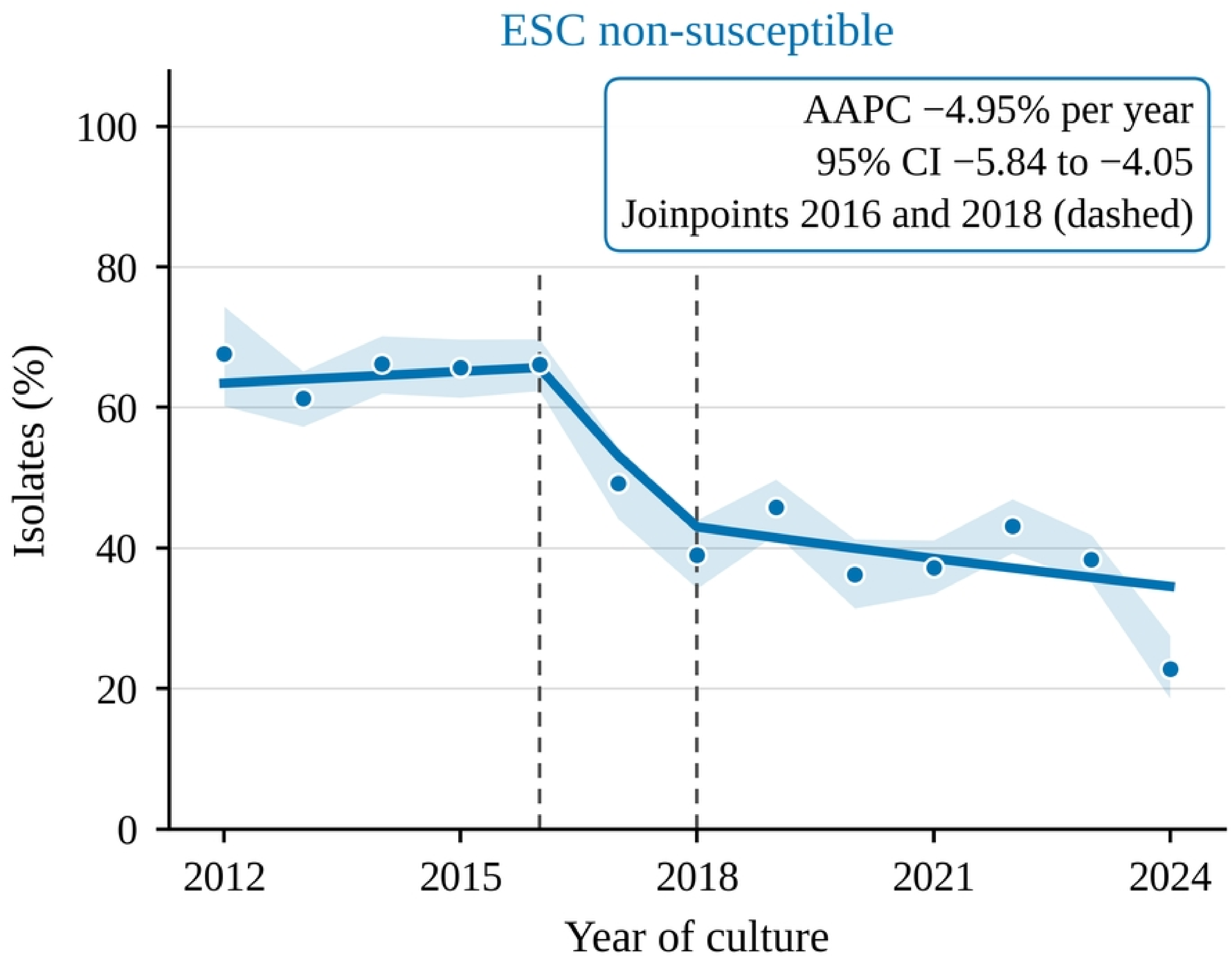
Annual prevalence of extended-spectrum cephalosporin non-susceptibility in *Escherichia coli*, 2012 to 2024, with the fitted segmented binomial regression line. Points are annual proportions among evaluable isolate-episodes; the shaded band is the Wilson score 95% confidence interval; the solid line is model-implied prevalence from the selected joinpoint model, not a smoothed interpolation; vertical dashed lines mark the selected joinpoints, and the annotation reports the crude average annual percentage change with its 95% confidence interval and the joinpoint years. AAPC, average annual percentage change; CI, confidence interval; ESC, extended-spectrum cephalosporin.

**Table 3.** Segmented binomial regression of the three co-primary resistance phenotypes in *Escherichia coli*, 2012 to 2024, with crude and adjusted average annual percentage change.

| **Outcome and period** | **Evaluable n** | **Events n** | **APC or AAPC, % per year (95% CI)** | **P value** | **Direction** |
|---|---|---|---|---|---|
| **ESC non-susceptibility (6,487 evaluable, 3,176 events)** |  |  |  |  |  |
| Segment 2012 to 2016 |  |  | +0.86 |  |  |
| Segment 2016 to 2018 |  |  | -19.09 |  |  |
| Segment 2018 to 2024 |  |  | -3.59 |  |  |
| AAPC, crude | 6,487 | 3,176 | −4.95 (−5.84 to −4.05) | <0.001 | Decrease |
| AAPC, adjusted | 6,487 | 3,176 | −3.70 (−4.61 to −2.78) | <0.001 | Decrease |
| **Carbapenem non-susceptibility (8,378 evaluable, 645 events)** |  |  |  |  |  |
| Segment 2012 to 2019 |  |  | +0.22 |  |  |
| Segment 2019 to 2021 |  |  | +43.87 |  |  |
| Segment 2021 to 2024 |  |  | +3.15 |  |  |
| AAPC, crude | 8,378 | 645 | +7.21 (+4.21 to +10.31) | <0.001 | Increase |
| AAPC, adjusted | 8,378 | 645 | +8.18 (+5.11 to +11.34) | <0.001 | Increase |
| **Difficult-to-treat resistance (6,309 evaluable, 107 events)** |  |  |  |  |  |
| Segment 2012 to 2017 |  |  | +29.25 |  |  |
| Segment 2017 to 2022 |  |  | -16.99 |  |  |
| Segment 2022 to 2024 |  |  | +99.86 |  |  |
| AAPC, crude | 6,309 | 107 | +15.57 (+6.84 to +25.02) | <0.001 | Increase |
| AAPC, adjusted | 6,309 | 107 | +17.75 (+8.31 to +28.01) | <0.001 | Increase |

***Note.*** Segments are defined by joinpoints selected by Bayesian information criterion over a grid constrained to at least 2 years from each study boundary and at least 2 years apart. Segment APCs are point estimates from the joinpoint model; confidence intervals for individual segments are given in eTable 5. AAPC is the length-weighted average of segment slopes over the whole period, with delta-method confidence intervals and patient-clustered robust standard errors. Adjusted estimates come from segmented modified-Poisson models with the same joinpoints, adjusted for age 65 years or older, male sex, ICU care level at culture, urinary specimen source and inpatient setting. P values for the crude AAPC are controlled for a false discovery rate of 5% across the three co-primary outcomes by the Benjamini-Hochberg procedure. Direction is read from whether the confidence interval excludes zero, not from the P value. AAPC, average annual percentage change; APC, annual percentage change; CI, confidence interval; DTR, difficult-to-treat resistance; ESC, extended-spectrum cephalosporin; ICU, intensive care unit; IQR, interquartile range; NS, non-susceptible.

In the prespecified era contrast, ESC-NS fell from 806 of 1,257 evaluable isolates (64.1%) in 2012 to 2014 to 650 of 1,751 (37.1%) in 2022 to 2024, a risk ratio of 0.58 (95% CI 0.54 to 0.62), an adjusted risk ratio of 0.66 (95% CI 0.60 to 0.72) and an absolute reduction of 27.0 percentage points (95% CI −30.4 to −23.5) (Table 4, eFig. 1 and 2).

**Table 4.**
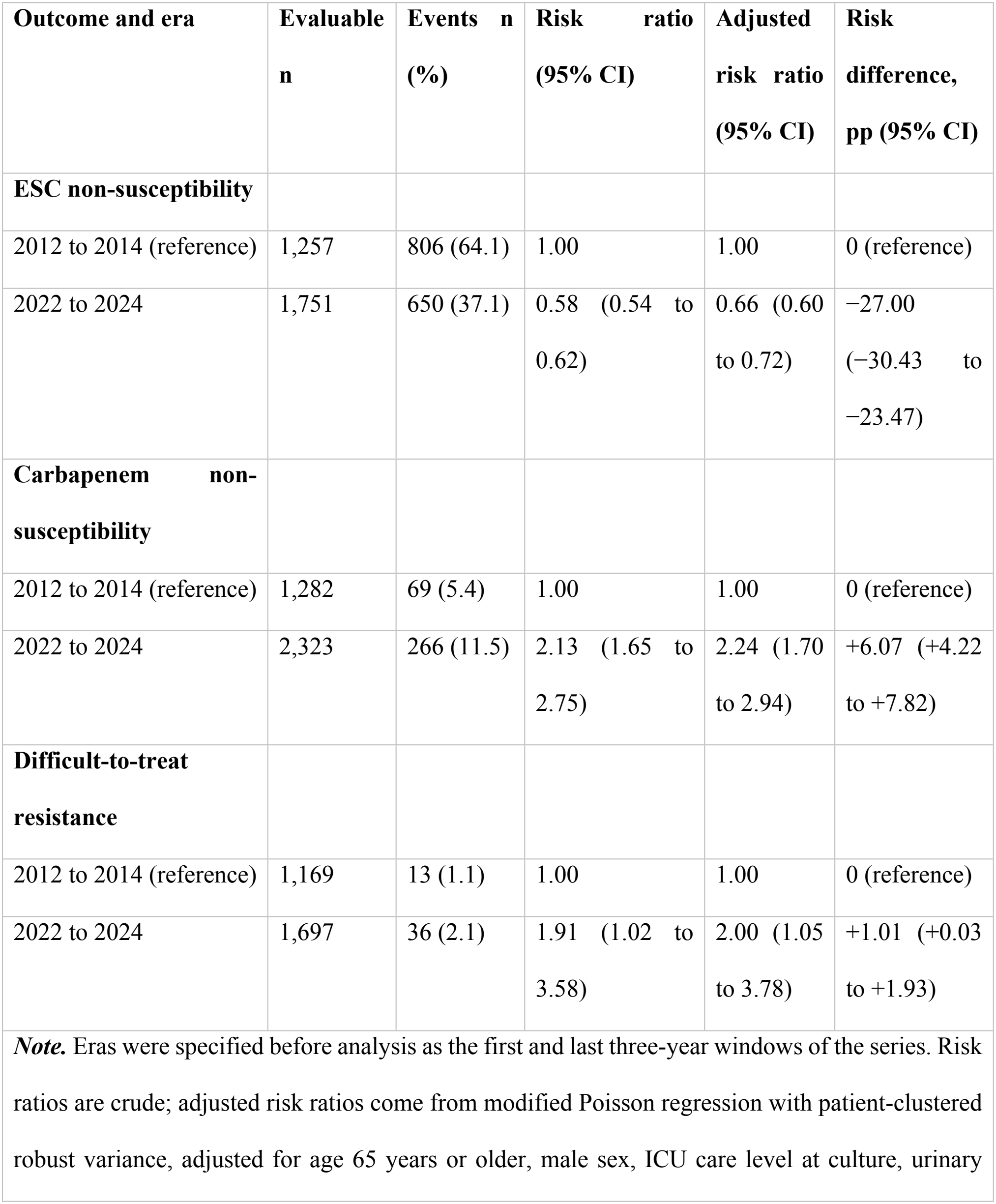
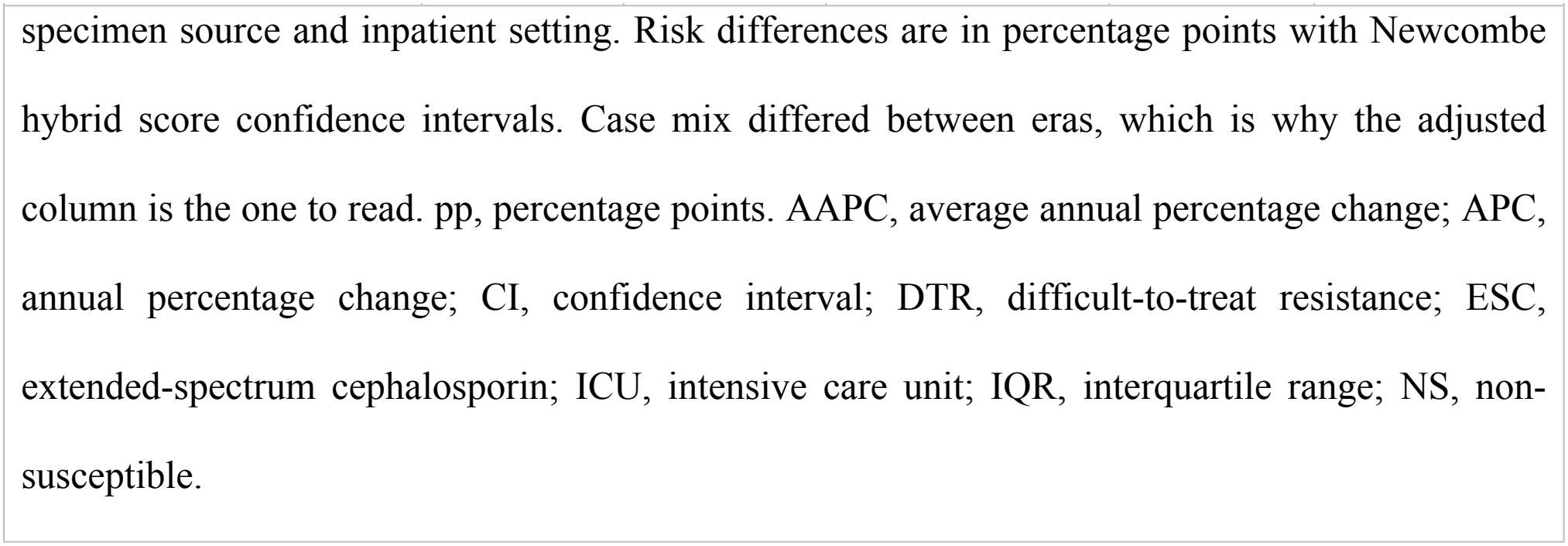
Resistance in the last three years of the series compared with the first three years, *Escherichia coli*, Aseer Central Hospital.

The decline was not an artifact of the changing test panel. It was reproduced within the fixed core-panel cohort (AAPC −5.60%; 95% CI −6.66 to −4.53; eFig. 3) and appeared independently in every constituent agent: ceftazidime −6.60% per year (95% CI −7.70 to −5.48), cefepime −8.45% per year (95% CI −9.56 to −7.33) and cefotaxime −15.29% per year (95% CI −17.74 to −12.76) (Table 5, eFig. 4). Bootstrap resampling of patients selected a two-joinpoint model in 100% of 2,000 resamples and placed the joinpoints between 2015 and 2018, and leave-one-year-out refitting gave AAPCs between −5.46% and −3.96% (eTable 6, eTable 7).

**Fig. 3.**
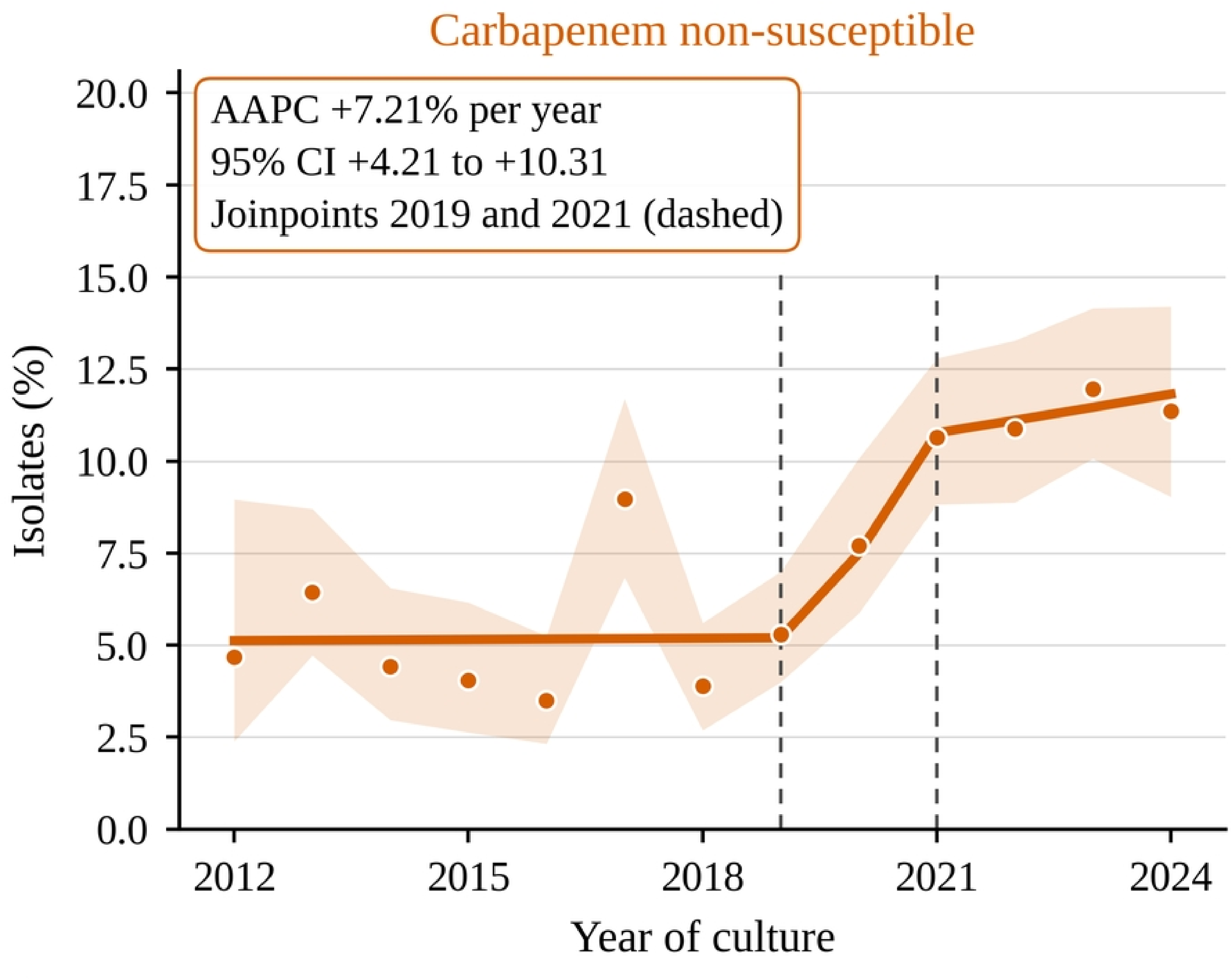
Annual prevalence of carbapenem non-susceptibility in *Escherichia coli*, 2012 to 2024, with the fitted segmented binomial regression line. Points are annual proportions among evaluable isolate-episodes; the shaded band is the Wilson score 95% confidence interval; the solid line is model-implied prevalence from the selected joinpoint model, not a smoothed interpolation; vertical dashed lines mark the selected joinpoints, and the annotation reports the crude average annual percentage change with its 95% confidence interval and the joinpoint years. AAPC, average annual percentage change; CI, confidence interval.

**Fig. 4.**
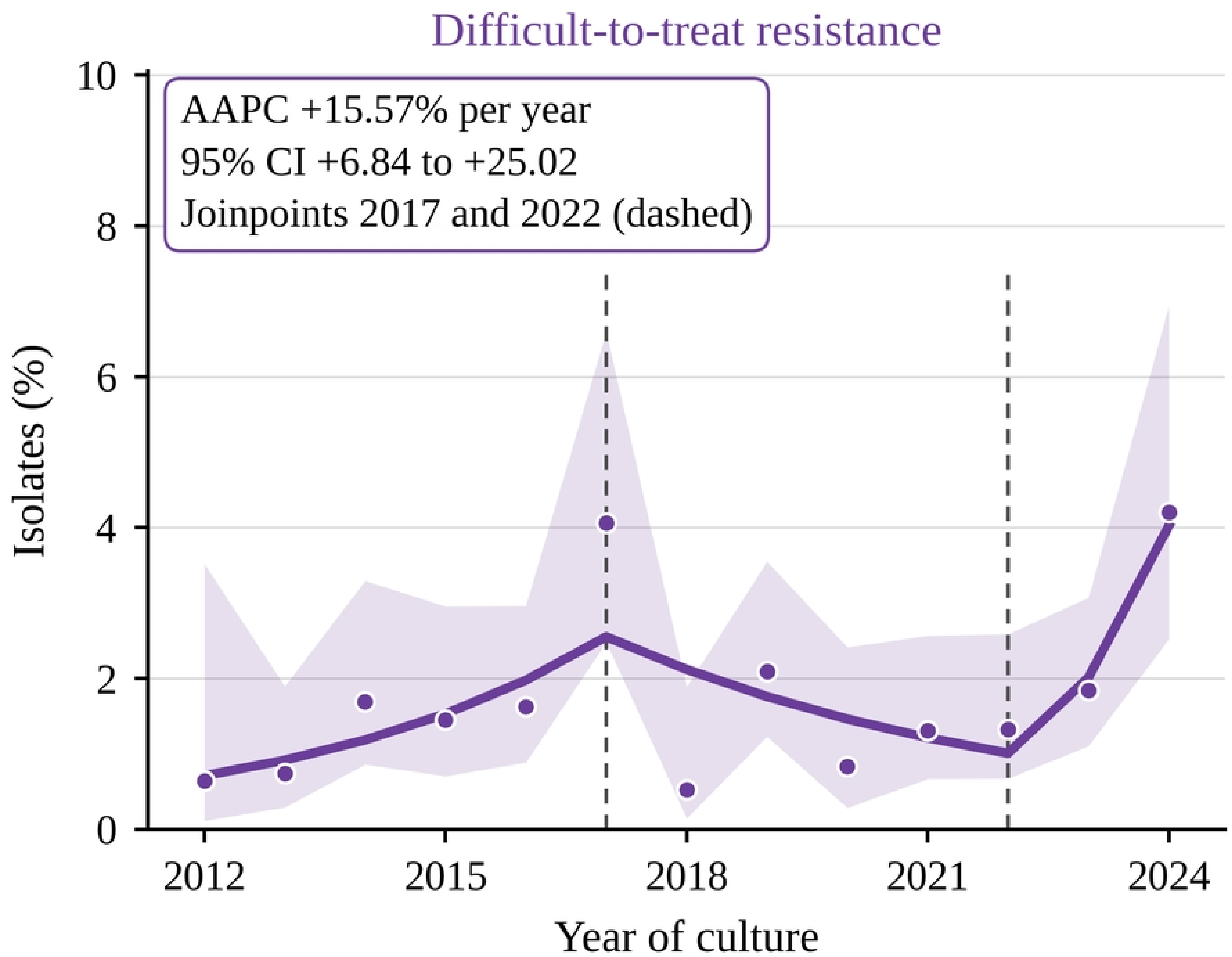
Annual prevalence of difficult-to-treat resistance in *Escherichia coli*, 2012 to 2024, with the fitted segmented binomial regression line. Points are annual proportions among evaluable isolate-episodes; the shaded band is the Wilson score 95% confidence interval; the solid line is model-implied prevalence from the selected joinpoint model, not a smoothed interpolation; vertical dashed lines mark the selected joinpoints, and the annotation reports the crude average annual percentage change with its 95% confidence interval and the joinpoint years. AAPC, average annual percentage change; CI, confidence interval; DTR, difficult-to-treat resistance.

**Table 5.**
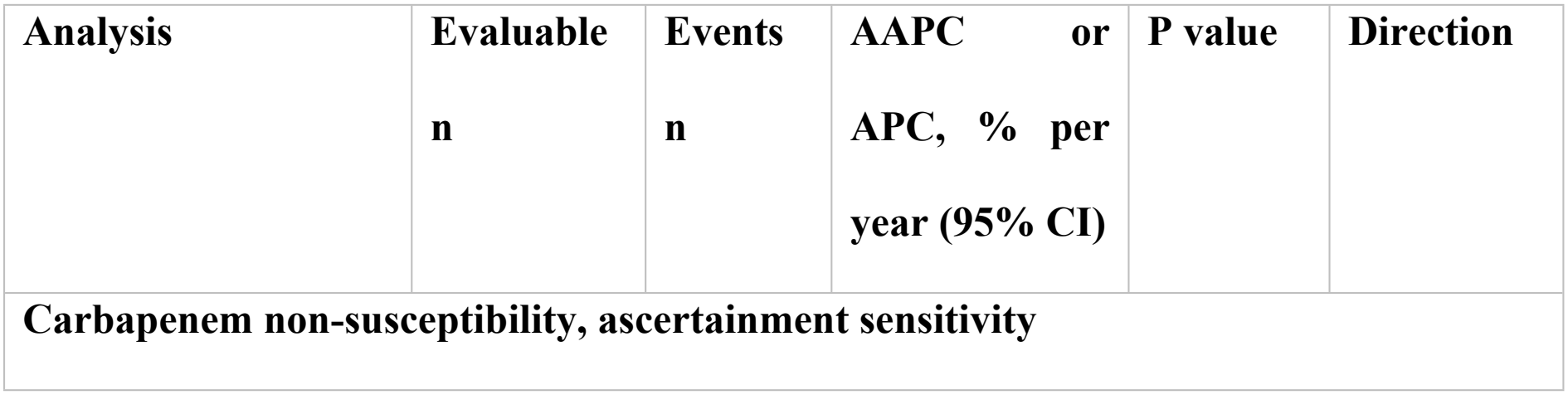
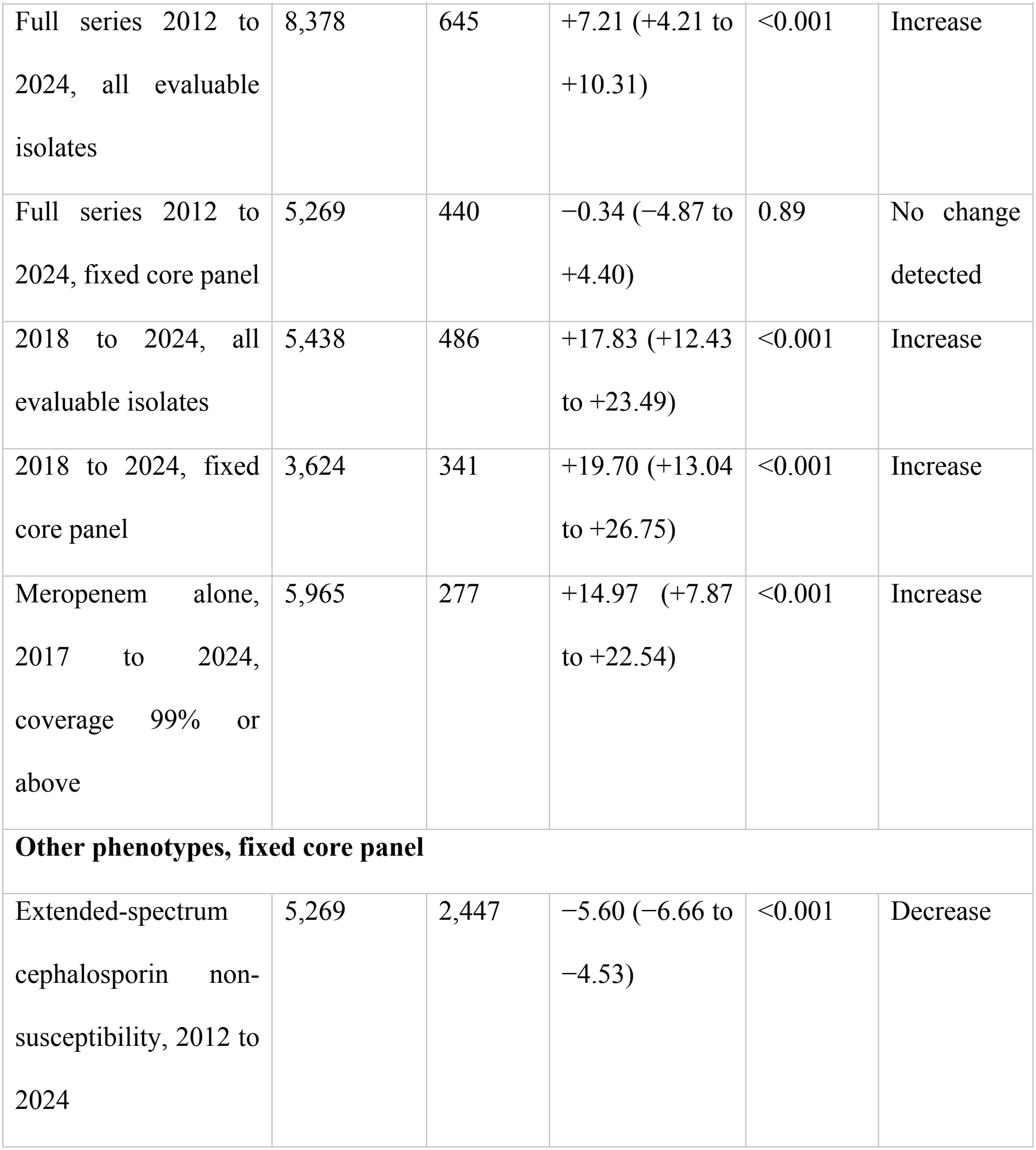
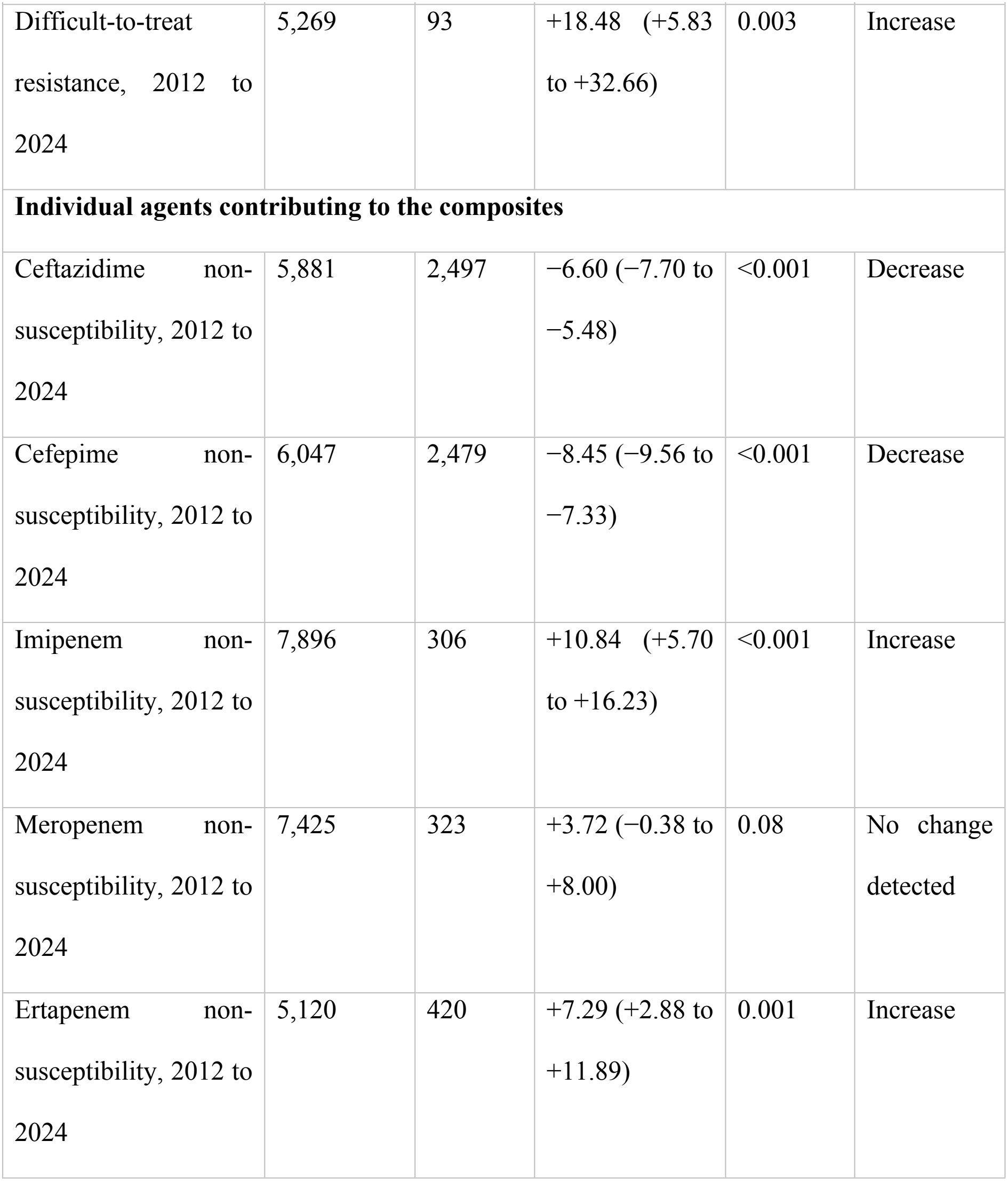
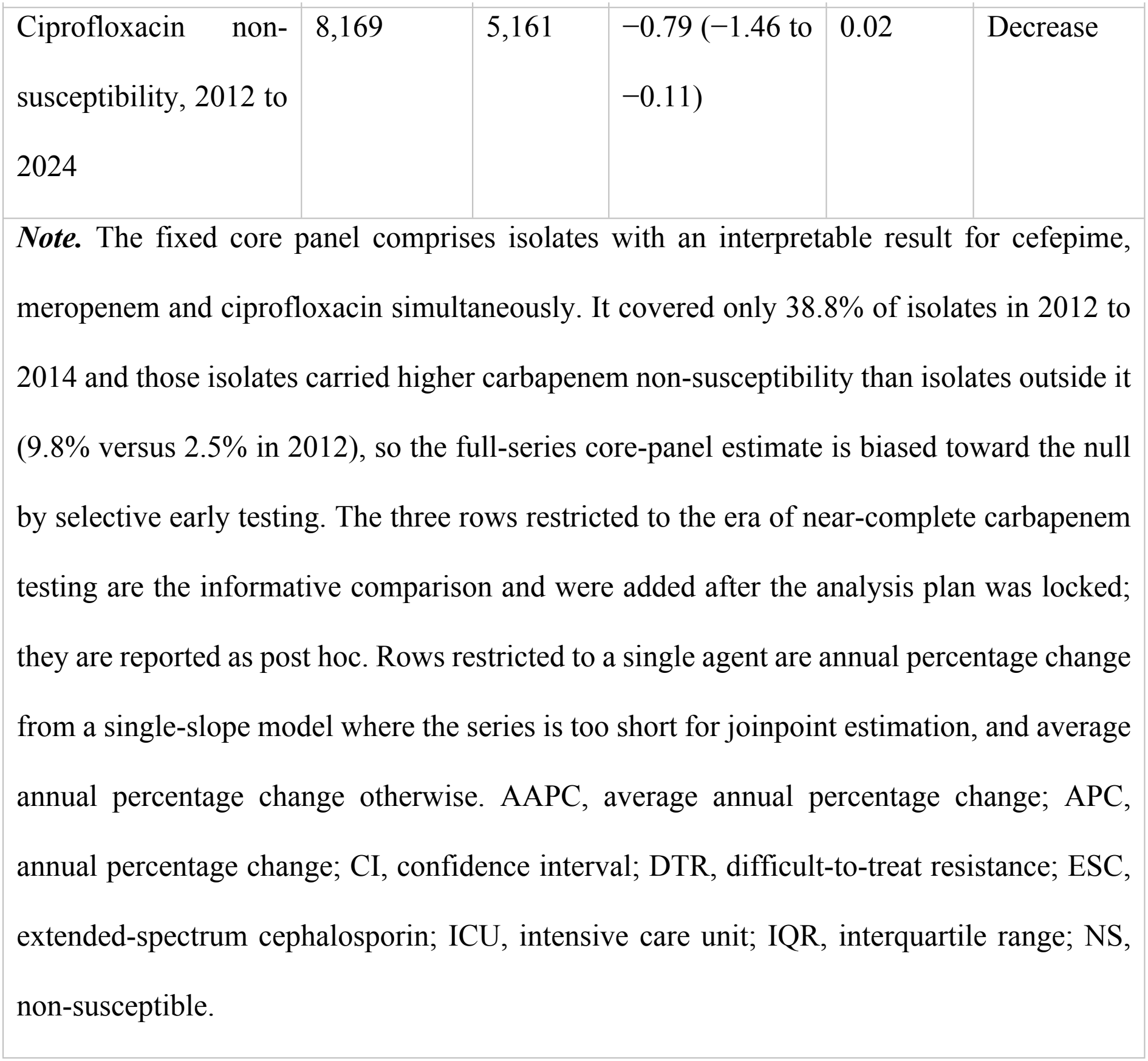
Ascertainment sensitivity analyses and agent-specific trends underlying the composite resistance phenotypes.

### Carbapenem non-susceptibility rose

Over the same period carbapenem non-susceptibility moved in the opposite direction, from 4.7% (8 of 171; 95% CI 2.4 to 9.0) in 2012 to 12.0% (116 of 970; 95% CI 10.1 to 14.2) in 2023 and 11.4% (66 of 581; 95% CI 9.0 to 14.2) in 2024 (Table 2, Fig. 3). Segmented regression selected joinpoints at 2019 and 2021, describing a flat phase through 2019 (APC +0.22% per year), a steep rise between 2019 and 2021 (APC +43.87% per year) and a plateau at the higher level thereafter (APC +3.15% per year). The average annual percentage change was +7.21% (95% CI +4.21 to +10.31; *P* < .001 after false discovery rate control), and adjustment strengthened rather than attenuated it (+8.18%; 95% CI +5.11 to +11.34; *P* < .001) (Table 3).

In the era contrast, carbapenem non-susceptibility rose from 69 of 1,282 evaluable isolates (5.4%) in 2012 to 2014 to 266 of 2,323 (11.5%) in 2022 to 2024, a risk ratio of 2.13 (95% CI 1.65 to 2.75), an adjusted risk ratio of 2.24 (95% CI 1.70 to 2.94) and an absolute increase of 6.1 percentage points (95% CI +4.2 to +7.8) (Table 4, eFig. 1 and 2).

The prespecified fixed core-panel analysis gave an apparently null result for this outcome across the full series (AAPC −0.34%; 95% CI −4.87 to +4.40), and the reason is instructive rather than reassuring (Table 5). The core panel covered only 30% of 2012 isolates and 38.8% of isolates in 2012 to 2014, and those early core-panel isolates were markedly enriched for resistance: carbapenem non-susceptibility was 9.8% inside the core panel in 2012 against 2.5% outside it. Selective early use of the broad panel on more complicated isolates therefore raises the baseline of the core-panel series and flattens its slope. Restricting instead to 2018 to 2024, the era in which carbapenem testing was near-universal, removes that selection and the two cohorts converge: carbapenem non-susceptibility rose by +17.83% per year among all evaluable isolates (95% CI +12.43 to +23.49; *P* < .001) and by +19.70% per year within the fixed core panel (95% CI +13.04 to +26.75; *P* < .001). These two analyses were added after the analysis plan was locked and are reported as post hoc.

Agent-level decomposition supports the composite. Imipenem non-susceptibility rose by +10.84% per year (95% CI +5.70 to +16.23) and ertapenem by +7.29% per year (95% CI +2.88 to +11.89) across the full series; meropenem rose by +3.72% per year over the full series (95% CI −0.38 to +8.00) and, restricted to 2017 to 2024 when its coverage was 99% or above, by +14.97% per year (95% CI +7.87 to +22.54; *P* < .001, post hoc) (Table 5, eFig. 5). Bootstrap resampling selected a two-joinpoint model in 92% of resamples and a one-joinpoint model in 8%, and leave-one-year-out refitting gave AAPCs between +4.99% and +9.11%, so the finding does not depend on any single year (eTable 6, eTable 7).

### Difficult-to-treat resistance rose

DTR remained uncommon but rose, from 0.6% (1 of 157) in 2012 to 4.2% (14 of 333; 95% CI 2.5 to 6.9) in 2024 (Table 2, Fig. 4). The average annual percentage change was +15.57% (95% CI +6.84 to +25.02; *P* < .001 after false discovery rate control), and +17.75% after adjustment (95% CI +8.31 to +28.01; *P* < .001) (Table 3). In the era contrast DTR rose from 13 of 1,169 (1.1%) to 36 of 1,697 (2.1%), a risk ratio of 1.91 (95% CI 1.02 to 3.58), an adjusted risk ratio of 2.00 (95% CI 1.05 to 3.78) and an absolute increase of 1.0 percentage point (95% CI +0.0 to +1.9) (Table 4). The rise was reproduced in the fixed core-panel cohort (AAPC +18.48%; 95% CI +5.83 to +32.66) (Table 5, eFig. 3).

With 107 events in total, DTR estimates are the least precise in this study, and the feasibility gate excluded it from four of the eight strata examined; the binding constraint was the ICU stratum, which contained 13 DTR events (eTable 4). Bootstrap intervals for the DTR AAPC were correspondingly wide (+7.02% to +43.03%), and an independent patient-bootstrap route gave +5.47% to +39.37%, so the direction of the DTR trend is well supported while its magnitude is not precisely estimated.

### Aggregate metrics moved in the opposite direction

Multidrug resistance by the Magiorakos definition fell across the same period, from 79.6% in 2012 to 2014 to 59.2% in 2022 to 2024 (AAPC −2.70%; 95% CI −3.33 to −2.07; risk ratio 0.74; 95% CI 0.71 to 0.78; absolute change −20.4 percentage points), and fluoroquinolone non-susceptibility was essentially unchanged (70.0% to 68.8%; AAPC −0.84%; 95% CI −1.50 to −0.16; risk ratio 0.98; 95% CI 0.94 to 1.03) (Supplementary eFig. 6; agent-level fluoroquinolone and piperacillin-tazobactam trends in Supplementary eFig. 7). A summary of the hospital’s resistance trajectory based on multidrug resistance alone would therefore have reported improvement over precisely the interval in which carbapenem non-susceptibility doubled and DTR doubled.

### Non-susceptibility across the CLSI-reportable panel

Across the full panel of agents reportable for *E. coli* under CLSI M100-Ed36, cumulative non-susceptibility spanned two orders of magnitude (eTable 1). Ampicillin carried the highest burden (3,336/4,458; 74.8%), followed by ciprofloxacin (5,161/8,169; 63.2%), levofloxacin (3,839/6,185; 62.1%), ampicillin-sulbactam (2,616/4,290; 61.0%), tetracycline (530/887; 59.8%), ceftriaxone (762/1,330; 57.3%) and trimethoprim-sulfamethoxazole (4,122/8,226; 50.1%). Carbapenems remained the least compromised class (imipenem 306/7,896, 3.9%; meropenem 323/7,425, 4.4%; ertapenem 420/5,120, 8.2%), followed by piperacillin-tazobactam (1,041/7,875; 13.2%) and amikacin (1,019/8,186; 12.4%). Among urinary isolates, to which their breakpoints are restricted, nitrofurantoin non-susceptibility was 319/2,801 (11.4%) and fosfomycin 43/677 (6.4%), the lowest values in the oral panel. Between the first and last three-year windows the ladder inversion held across the panel: non-susceptibility fell for the penicillins and beta-lactam combinations (ampicillin 86.3% to 70.2%, ampicillin-sulbactam 68.8% to 60.5%, amoxicillin-clavulanate 56.4% to 35.8%, piperacillin-tazobactam 22.4% to 12.8%), for every cephalosporin tested in both windows (cefazolin 65.4% to 9.1%, cefuroxime 67.6% to 36.1%, cefoxitin 26.6% to 24.5%, cefotaxime 53.3% to 23.5%, ceftriaxone 63.4% to 51.0%, ceftazidime 57.9% to 26.8%, cefepime 62.7% to 23.9%), for aztreonam (65.0% to 27.1%), for the aminoglycosides (amikacin 25.7% to 9.1%, gentamicin 40.9% to 18.9%, tobramycin 54.9% to 27.3%), for the fluoroquinolones (ciprofloxacin 68.7% to 61.5%, levofloxacin 67.9% to 60.7%), for trimethoprim-sulfamethoxazole (60.3% to 46.6%) and for nitrofurantoin (18.5% to 8.9%), while it rose for every carbapenem (ertapenem 7.6% to 10.4%, imipenem 2.6% to 5.2%, meropenem 3.5% to 6.3%). The only other increases were tetracycline (63.0% to 71.9%) and fosfomycin among urinary isolates (5.3% to 23.6%), both on small late-window denominators (96 and 72 tested, respectively). Cefotetan was tested in a single isolate across the whole series and its percentage is suppressed per CLSI M39-Ed5.

## Discussion

Across 13 years and 8,437 *E. coli* isolate-episodes, the resistance burden at this hospital did not simply grow or shrink. It relocated. Non-susceptibility to third- and fourth-generation cephalosporins fell by 27.0 percentage points while carbapenem non-susceptibility doubled and difficult-to-treat resistance doubled. The clinical meaning of that pattern is directional: in the first three years of the series, cephalosporin resistance was the dominant obstacle and carbapenems remained reliable in about 95% of isolates; by the last three years the cephalosporin obstacle had receded but roughly one *E. coli* isolate in nine was carbapenem non-susceptible. The agent class that functions as the escalation target deteriorated while the class escalated from improved.

Three features make us treat the carbapenem finding as real rather than as a testing artifact. First, the carbapenem denominator is the most complete in the dataset at 99.3%, whereas the cephalosporin denominator is 76.9%; the outcome least vulnerable to panel drift is the one that rose. Second, the rise appears independently in imipenem and in ertapenem across the full series and in meropenem within the interval in which meropenem coverage was 99% or above. Third, the apparent contradiction from the fixed core-panel analysis resolved to a selection effect with a measurable direction: the core panel captured only 30% of 2012 isolates and those isolates carried nearly four times the carbapenem non-susceptibility of isolates outside it, which biases the full-series core-panel slope toward the null. Once the analysis is restricted to the era of near-universal carbapenem testing, the full cohort and the fixed panel agree closely at +17.8% and +19.7% per year. We report that resolution rather than the headline discrepancy alone because the discrepancy is exactly the kind that, left unexamined, would justify dismissing the result. The direction of travel also has external anchors: carbapenemase-producing *E. coli* and *K. pneumoniae*, dominated by OXA-48 and NDM enzymes, are established across Gulf Cooperation Council hospitals [9–10], and parallel surveillance at this hospital has documented escalating carbapenem non-susceptibility in *Klebsiella* species [12] and in *Morganellaceae* [13], which argues for a facility-level process rather than an *E. coli*-specific testing artifact.

The decline in cephalosporin non-susceptibility is equally well supported and is unlikely to be an artifact, since it appears in each constituent agent separately and is reproduced in the fixed-panel cohort. Its cause is not identifiable from these data. Three explanations are compatible with what we observed and cannot be separated here. A genuine reduction in circulating extended-spectrum beta-lactamase-producing lineages is plausible; regional prevalence is high but heterogeneous across centers and periods [6, 8, 11]. So is the large case-mix shift: the outpatient share of isolates rose from 0.2% to 22.8% and the comorbidity burden fell by two thirds, and community urinary isolates are systematically less resistant than inpatient isolates. Adjustment attenuated the cephalosporin decline from −4.95% to −3.70% per year but did not remove it, which suggests case mix contributes without accounting for the whole effect. A stewardship effect is also possible: Saudi Arabia adopted a national action plan on antimicrobial resistance in 2017, renewed for 2022 to 2025 [34], stewardship programs expanded across Saudi hospitals over the same interval [35], and pre-post evaluations in comparable Saudi settings have shown measurable reductions in broad-spectrum consumption [36]; however, we had no antimicrobial consumption data and therefore make no claim about prescribing at this facility. The pandemic years also fall inside the series: hospital-onset resistant infections rose internationally during 2020 to 2021 [37–38], and a contribution of pandemic-era infection-control disruption to the carbapenem rise cannot be excluded.

Notably, adjustment moved the carbapenem estimate in the opposite direction, strengthening it from +7.21% to +8.18% per year. The case-mix shift toward outpatients and less comorbid patients would, on its own, be expected to reduce measured resistance; carbapenem non-susceptibility rose in spite of it.

The most actionable observation is the divergence between the aggregate metric and the last-line phenotypes. Multidrug resistance as defined by Magiorakos et al. fell by 20.4 percentage points over precisely the interval in which carbapenem non-susceptibility rose by 6.1 percentage points and DTR by 1.0 percentage point. This is not a defect in the Magiorakos definition, which was designed for international comparability of resistance patterns rather than for tracking therapeutic reserve [21]; measured multidrug-resistance rates are also known to swing several-fold with the choice of aggregate definition alone [22]. It is a defect in using that definition alone as a stewardship indicator. A dashboard reporting multidrug resistance for *E. coli* at this hospital would have shown steady improvement across the period in which the therapeutic ladder was inverting. Reporting carbapenem non-susceptibility and DTR alongside it, with their evaluability denominators, would have shown the opposite and would have prompted a different response.

Our DTR figure warrants comment against the literature that defines it. Kadri et al., 2018 [23] reported DTR in 0.04% of *E. coli* bloodstream isolates across 173 United States hospitals; the corresponding figure here is 1.70% across all specimen sources. Part of that gap is definitional: our data merge intermediate with resistant, so our DTR over-calls relative to the resistance-based original, in one direction only. Part is likely to be a genuine regional difference, and part reflects a broader specimen mix than bloodstream isolates alone. The comparison should therefore be read as an order-of-magnitude signal that merits confirmation with resistance-level data, not as a like-for-like contrast. Difficult-to-treat resistance has also been rising in United States surveillance since its description [24], and it carries prognostic weight locally: in a 12-year respiratory cohort from this center, DTR, and not carbapenem non-susceptibility alone, was associated with 30-day mortality [39].

The full-panel results add a practical counterweight for outpatient therapy. Among urinary isolates, nitrofurantoin (11.4%) and fosfomycin (6.4%) showed the lowest non-susceptibility in the oral panel, consistent with the preserved activity of both agents against multidrug-resistant and extended-spectrum beta-lactamase-producing *E. coli* reported elsewhere [40], and both are first-line options for uncomplicated cystitis in international practice guidelines [41]. Steering empiric therapy toward such Access-category urinary agents, rather than toward fluoroquinolones whose non-susceptibility here exceeds 60%, is exactly the redistribution of use that the WHO AWaRe framework is designed to encourage [42]. The apparent rise in fosfomycin non-susceptibility in the last window (5.3% to 23.6%) rests on 72 tested urinary isolates and requires confirmation before it changes practice, but it marks the agent for which continued surveillance carries the highest marginal value. At the intravenous end, piperacillin-tazobactam non-susceptibility of 13.2%, falling across the series, supports carbapenem-sparing strategies, including infusion-optimized dosing, where susceptibility is documented [43].

This study has limitations beyond the four declared in the Methods. It is a single-center analysis from one region, and the case-mix shift we documented limits generalization of the absolute levels even within Saudi Arabia. Infection syndrome was undocumented in 79.3% of records, so we used specimen source group rather than a clinically adjudicated syndrome, and no distinction between colonization and infection was possible. The first and last calendar years are partial, beginning 12 August 2012 and ending 15 August 2024, which the segmented model treats as full years; leave-one-year-out refitting showed that no conclusion depended on either boundary year. Laboratory ESBL confirmatory testing was recorded for 848 isolates but no negative result was ever entered, so those columns cannot yield a prevalence and were not used. Finally, in-vitro susceptibility is not clinical efficacy; these phenotypes describe resistance patterns and do not prescribe therapy.

Three implications follow for this institution and, we suspect, for others with similar surveillance architecture. Empiric carbapenem monotherapy for severe *E. coli* infection now carries a materially higher failure probability than it did a decade ago and should be reviewed against the current local antibiogram rather than against institutional memory. The laboratory needs carbapenemase confirmation, phenotypic at minimum and molecular where feasible, because without it a doubling in carbapenem non-susceptibility cannot be attributed to a transmissible mechanism and cannot be acted on by infection prevention; genotyping in *Klebsiella* from this hospital has already demonstrated circulating carbapenemases [12], and *E. coli* warrants the same confirmation. And local stewardship reporting should carry last-line phenotypes with their denominators rather than an aggregate multidrug-resistance percentage, because over this period the aggregate metric pointed the wrong way.

## Conclusion

Between 2012 and 2024, resistance in *E. coli* at a Saudi tertiary hospital moved up the therapeutic ladder. Extended-spectrum cephalosporin non-susceptibility fell by 27.0 percentage points while carbapenem non-susceptibility and difficult-to-treat resistance each approximately doubled, and an aggregate multidrug-resistance metric fell throughout. Surveillance that reports only aggregate multidrug resistance will misrepresent the direction of change in exactly the situations where the direction matters most.

## Data Availability

The minimal dataset cannot be shared publicly due to patient privacy restrictions imposed by the Institutional Review Board of the Aseer Health Cluster (IRB #F7-2-2025 registration H-06-B-091) . De-identified minimal data are available upon reasonable request from the Institutional Review Board of the Aseer Health Cluster, Abha, Saudi Arabia. All statistical code, equations, and aggregated data needed to reproduce the findings are included in the manuscript and Supporting Information.

## Acknowledgments

The authors gratefully acknowledge Aseer Central Hospital, Abha, Saudi Arabia, for facilitating data collection and laboratory services, and the College of Medicine, King Khalid University, Abha, Saudi Arabia, for its academic and research support for funding this work through Small Research Projects funding under grant number RGP1/289/46. The authors would also like to extend the acknowledgment for Princess Nourah bint Abdulrahman University Researchers Supporting Project (PNURSP2026R968), Princess Nourah bint Abdulrahman University, Riyadh, Saudi Arabia.

